# Simulated state-based federated learning for predicting zero-dose vaccination status in Nigeria: a temporal validation study

**DOI:** 10.64898/2026.11.30.26369106

**Authors:** Kayode Raphael Fowobaje, Alfred Ayo Ayenigba, Gboyega Ajibola

## Abstract

Can Nigerian states train a shared model of childhood vaccination status as accurately as a model trained on pooled records? We simulated state-based federated learning with Nigeria Demographic and Health Survey data for children aged 12–23 months. The outcome was recorded non-receipt of the first dose of a diphtheria–tetanus–pertussis-containing vaccine. We developed models on 16,831 children surveyed in 2008, 2013 and 2018 and evaluated them on 4,914 children in the 2024 survey round, including 1,750 with zero-dose status. The primary comparison used two neural networks with the same architecture and predictors. One trained on pooled records and the other combined updates from 37 state-level clients using federated proximal optimisation (FedProx). Each network averaged predictions across five initialisations. The survey-weighted Brier score was 0.157023112800627 for centralised training and 0.162729897494859 for FedProx. The paired FedProx-minus-centralised difference was 0.00570678469423227 (95% confidence interval 0.0036107667616002 to 0.00792311571867476, p = 2.2068520180666e-07). With both methods restricted to 1,128 final gradient updates per initialisation, the difference was 0.00502889141634728 (95% confidence interval 0.00303587986187797 to 0.00700556314073627, p = 1.25274931921115e-06). Pooled ridge regression achieved a Brier score of 0.157839906943274. Centralised training yielded more accurate probabilities in the later survey under both update budgets. The comparison quantifies the performance difference under full participation and pooled preprocessing. Outreach effectiveness and operational privacy were outside the study design.

**Author summary:** A national vaccination programme can use household surveys to study which children have missed their first routine dose. When records are held separately in different states, researchers face a practical choice about how to analyse them. We compared two ways of learning from the same Nigerian survey records. The first brought the records together to train one model. The second trained a copy of the model in each state and combined the updates. We used three earlier surveys for training and a later survey to check the predicted probabilities against children’s recorded vaccination histories. Training on pooled records gave more accurate probabilities. The advantage persisted when we limited both approaches to the same number of final training updates. A simpler regression model trained on pooled records also performed well. These findings give researchers a benchmark for deciding what accuracy to expect when they change how training is organised. Whether providing predictions helps a vaccination team reach additional children requires a study of outreach itself.

## Introduction

Missing the first dose of a diphtheria–tetanus–pertussis (DTP)-containing vaccine and discontinuing the series after that dose represent different gaps in immunisation. In the 2018 Nigeria Demographic and Health Survey (DHS), Aheto and colleagues examined receipt of the first pentavalent dose separately from receipt of the third dose among children who had started the series [1]. Across earlier Nigerian surveys, maternal education and household wealth accounted for part of the change in zero-dose prevalence, with different contributions across zones and between urban and rural areas [2]. A separate analysis of basic immunisation found differences by household wealth, maternal education, antenatal care and place of delivery [3]. These findings provide a rationale for examining family circumstances and contact with health services when predicting first-dose status.

Geographic differences in vaccination also raise a question about how to train a prediction model. States can contribute updates to a shared model while holding their records locally. An international hospital collaboration used this approach to predict oxygen requirements in patients with COVID-19 and compared performance with models trained at individual sites [4]. For a programme with permission to pool survey records, a second benchmark matters: the accuracy attainable when one model can train on the entire development sample.

We compared proximal federated training with centralised training for the same neural network, using each Nigerian state and the Federal Capital Territory as a simulated data holder. We asked whether the two approaches assigned equally accurate probabilities to children in a subsequent survey round and whether matching their final training updates changed the direction of the difference. We also compared both approaches with a pooled regression model and examined the distribution of prediction error across states.

## Materials and methods

### Survey population and outcome

We analysed repeated cross-sectional Nigeria DHS data for 2008, 2013, 2018 and 2024. State and urban or rural residence defined sampling strata in the held-out survey, which selected enumeration areas and then households. Fieldwork for the round labelled 2024 took place from 1 December 2023 to 7 May 2024 [5]. The child recode supplied one record per child. Maternal and household characteristics were linked through survey-specific identifiers. All living children aged 12–23 completed months with a positive sampling weight and classifiable vaccination status were eligible. The available surveys determined the sample size. We used recorded age in months or, when absent, the difference between interview and birth century-month codes.

The first DTP-containing dose was the reference vaccination. In the harmonised child recode field H3, an explicit negative response (code 0) defined zero-dose status. A vaccination date on a card, a maternal report of receipt or a card mark (codes 1–3) defined receipt. We excluded unclassifiable responses. Children without a card remained eligible, and receipt of another antigen left this DTP-based definition unchanged. The outcome describes vaccination status at interview.

We used 2008 and 2013 for initial training, selected model settings against 2018 validation performance and refitted selected models on all three development rounds. We reserved the entire 2024 round for evaluation. Each state and the Federal Capital Territory constituted one of 37 clients. The same geographic units appeared in development and evaluation. The design therefore tests transfer across survey rounds within previously represented states.

### Predictors and training

The predictor set combined child age, sex, birth order, multiple birth, preceding birth interval and maternal age at delivery with maternal education, employment, parity, marital status, religion and ethnicity. Household predictors included wealth, size, characteristics of the household head, rural or urban residence, water, sanitation, electricity, housing materials and cooking fuel. Additional fields described partner education and occupation, media exposure, insurance, reported barriers to care, antenatal care and delivery. Vaccination responses and card possession were excluded from the predictor set. State identified the training client. We fitted the feature encoder on development data. Numeric inputs were centred and scaled after training-median replacement of missing values and accompanied by missingness indicators. Categorical inputs had separate representations for missing and previously unseen levels. The specification contained 49 candidate fields. Entirely missing and constant fields in the training set supplied no model coefficients. S1 Data gives survey-specific missingness, including structurally absent preceding intervals for first births. The neural networks used one hidden layer of 32 rectified linear units, dropout of 0.1 and a sigmoid output. Training minimised weighted binary cross-entropy in minibatches of up to 64 children. Within each training round of survey data we normalised sampling weights to give each survey year equal total mass. Centralised training combined all records. In federated training, every state started from the current server parameters, completed one local epoch and returned its update. The server averaged updates in proportion to each state’s share of development weight. Feature encoding was fitted centrally in this simulation.

Federated averaging (FedAvg) combined local models directly [6]. FedProx added a penalty on departure from the current server parameters [7]. SCAFFOLD used client and server control variates to adjust local gradients [8]. Centralised training, FedAvg and FedProx used Adam updates, whereas SCAFFOLD used stochastic gradient updates. We selected settings by weighted validation Brier score with a maximum of 300 rounds and a stopping patience of 30 rounds. The selected centralised and FedProx models both used a learning rate of 0.01 and an L2 penalty of 0.001. The selected FedProx coefficient was 0.1. We averaged predicted probabilities over five initialisations for each neural method. We also evaluated pooled ridge logistic regression and gradient boosting on the same children. Ridge logistic regression used a fixed penalty of 0.01. The selected boosting model had 100 trees, interaction depth 6, a minimum of 20 observations per terminal node and a learning rate of 0.03.

### Evaluation and uncertainty

The Brier score is the mean squared difference between a predicted probability and the binary outcome. We weighted this mean by the child’s DHS sampling weight. For the primary comparison, we subtracted the centralised network’s squared error from the FedProx squared error for each child before averaging. A positive difference favours centralised training. To quantify sampling uncertainty in the evaluation cohort, we resampled primary sampling units within 2024 strata while keeping each child’s two predictions paired. In strata containing n units, we drew n − 1 with replacement and rescaled their multiplicities by n/(n − 1). Singleton strata retained a multiplier of one [9]. We report the 2.5th and 97.5th percentiles of 1,000 draws. The two-sided p-value compares the observed difference divided by its bootstrap standard error with the standard normal distribution.

For a separate assessment of training variation, we resampled development and evaluation clusters independently. In each draw we refitted the encoder and all five initialisations per ensemble at the selected hyperparameters. The 2008 development component used 12 zone-by-residence strata; the original survey selected clusters within state-by-residence strata [10]. We report the 200-draw interval as a sensitivity analysis under the implemented resampling scheme. The primary evaluation used only 2024 strata. In the update-matched sensitivity analysis, each centralised fit stopped after the same number of minibatch updates as its FedProx counterpart. Tuning effort, batch composition, arithmetic operations and communication costs remained method-specific.

Secondary measures were log loss, area under the receiver operating characteristic curve (AUROC), average precision, and the intercept and slope from a weighted regression of the binary outcome on the log odds of the prediction. For calibration plots, we formed groups using each model’s unweighted prediction deciles and calculated survey-weighted mean predictions and observed proportions within each group. Subgroup reporting required at least 20 events, 20 non-events and 10 sampling units. We used pointwise intervals without multiplicity adjustment for descriptive comparisons by state, residence, wealth, maternal education and child sex. We performed the analysis in R 4.6.1.

### Ethics and research transparency

This study used fully anonymised, public-use data from the 2008, 2013, 2018 and 2024 Nigeria Demographic and Health Surveys. The National Health Research Ethics Committee of Nigeria and the ICF Institutional Review Board approved the original survey protocols. Participants or the parents or guardians of participating children gave informed consent during primary data collection. In the 2024 survey, interviewers recorded whether respondents agreed to be interviewed [5]. The authors obtained authorised access from the DHS Program. Because this analysis used only de-identified secondary data and involved no new participant contact, additional institutional ethics approval and new participant consent were not required.

## Results

### Development and temporal evaluation cohorts

Of 21,852 living children aged 12–23 months with positive sampling weights, 107 had unclassifiable vaccination status: 42 in 2008, 24 in 2013, 18 in 2018 and 23 in 2024. The remaining 21,745 children included 9,081 with zero-dose status (Table 1). Development comprised 16,831 children from 3,090 sampling units. The held-out sample comprised 4,914 children from 1,286 units, of whom 1,750 were zero-dose. Survey-weighted prevalence was 37.0060252159026% in the evaluation cohort.

**Table 1.** Eligible children and zero-dose vaccination status by survey round.

| **Year** | **Children** | **Zero-dose** | **Sampling units** | **Weighted zero-dose (%)** |
|---|---|---|---|---|
| 2008 | 4980 | 2477 | 872 | 47.9427495697163 |
| 2013 | 5810 | 2723 | 889 | 49.3944351636499 |
| 2018 | 6041 | 2131 | 1329 | 35.0316512475927 |
| 2024 | 4914 | 1750 | 1286 | 37.0060252159026 |

### Predictive accuracy and calibration

The centralised network achieved the lowest Brier score among the six models, followed by pooled ridge regression (Table 2). The centralised Brier score was 0.157023112800627 (95% confidence interval 0.149566830835255 to 0.164403359473253). The FedProx score was 0.162729897494859 (0.155178929085703 to 0.170028829257039). On the same children, the paired excess loss for FedProx was 0.00570678469423227 (95% confidence interval 0.0036107667616002 to 0.00792311571867476, standard error 0.00110148067782186, p = 2.2068520180666e-07). All 200 requested five-seed training-and-evaluation refits returned estimates. Their 95% interval was 0.000347948005903694 to 0.00830794093223504 under the historical stratum definition described in the methods.

**Table 2.** Survey-weighted predictive performance in the 2024 evaluation cohort.

| **Model** | **Brier score** | **AUROC** | **Average precision** |
|---|---|---|---|
| Centralised | 0.157023112800627 | 0.836821446906359 | 0.751734751950066 |
| FedProx | 0.162729897494859 | 0.826535254037493 | 0.740942522267297 |
| FedAvg | 0.160801058578666 | 0.829527780486496 | 0.746028466512238 |
| SCAFFOLD | 0.165670777331946 | 0.824795182025417 | 0.736818095352367 |
| Boosting | 0.161907501033582 | 0.831997515747746 | 0.747692410723234 |
| Ridge | 0.157839906943274 | 0.836066246520883 | 0.749532470421469 |

The centralised network also had the highest observed AUROC and average precision. Its log loss was 0.475865135697523, compared with 0.492412549437689 for FedProx. The calibration slopes were 0.99515509847623 for ridge regression, 1.03918934488226 for the centralised network and 1.05726038041115 for FedProx. Their respective calibration intercepts were −0.0772599837990665, −0.123690599498207 and −0.149238594600633. Fig 1 places the predicted probabilities on the same scale as the observed zero-dose proportions. S1 Data gives the exact estimates and pointwise intervals for each performance measure.

Fig 1. Calibration of predicted zero-dose probabilities in the 2024 Nigeria DHS. Each panel shows one model evaluated on the same 4,914 children. Each point gives the survey-weighted mean prediction and observed proportion in a model-specific prediction group. The dashed diagonal denotes equality.

### Training budget and geographic variation

The selected centralised model used 35 epochs and 9,205 minibatch updates per seed. FedProx used four communication rounds and 1,128 updates per seed, with an estimated 41,300,288 parameter-exchange bytes. The update-matched centralised network had a Brier score of 0.157701006078512. The paired FedProx excess was 0.00502889141634728 (95% confidence interval 0.00303587986187797 to 0.00700556314073627; standard error 0.00103750371511033, p = 1.25274931921115e-06). Thus matching the final update count preserved the direction of the comparison. S1 Appendix documents the training costs of all four neural methods.

Twenty-two state-level clients met the subgroup interval criteria. The centralised network’s point estimate of Brier score was lower than that of FedProx in 17 of these 22 clients. In urban children the scores were 0.127708104366963 for centralised training and 0.132516151231631 for FedProx. In rural children they were 0.176365142718952 and 0.182664914245424, respectively. These comparisons describe variation in prediction error within the observed populations. They do not test between-state interactions or establish geographic equity.

## Discussion

Children in the 2024 survey received more accurate probabilities from the centralised network than from FedProx. The direction persisted when we gave the centralised network the same number of final gradient updates as FedProx. The pooled ridge model is an important comparator for this result. With a Brier score of 0.157839906943274, it incurred less probability error than each of the three federated networks. Model complexity alone therefore did not account for the performance ordering.

The comparison depends on what a data holder could otherwise do. A facility limited to local records faces a different choice from a national programme permitted to pool records. The multisite clinical study by Dayan and colleagues examined the gain over training at individual institutions [4]. Our experiment measured the cost relative to pooling. Both questions matter, but their answers address different governance arrangements. The present study did not estimate the gain from collaboration over a separately trained model in each Nigerian state.

A national average also conceals differences in the populations for which performance can be estimated. Fifteen of the 37 clients had insufficient outcome or cluster counts for subgroup reporting. In Nigeria, geospatial models have used a separate 2021 household survey to map the prevalence of zero-dose status across areas [11]. Those maps locate geographic concentrations. Our predictions concern recorded status for individual children with household and maternal information already available at interview. Neither an area prevalence estimate nor a child-level Brier score establishes how many additional children an outreach programme would vaccinate.

Several features constrain interpretation. Vaccination histories include maternal report, and eligibility required a classifiable response. The target is recorded status among interviewed households. Predictions were made using survey information collected after birth, without prospective field deployment. All clients participated, state boundaries were known, and preprocessing used pooled development records. No secure aggregation, differential privacy or real-world network traffic was tested. The reported byte count measures model-parameter transfers and excludes transport overhead and additional control traffic. The experiments also gave different numbers of candidate settings and final updates to different procedures. Matching final updates addresses only one of these differences.

Two design features matter for interpreting these estimates. The antenatal provider field m2c identified an auxiliary midwife in the earlier surveys and a community health extension worker in 2024. All six models encountered this change in predictor meaning. For the historical training-refit sensitivity, resampling within 12 zone-by-residence strata in 2008 allowed exchanges across states that the original sampling design kept separate [10]. That interval describes the implemented scheme. The primary paired interval and update-matched interval both conditioned on fitted predictions and used only the 2024 sampling frame.

For the recorded vaccination histories of children in a later Nigerian survey, pooling development records gave better probability estimates than the selected FedProx implementation. Where sharing child-level records is impracticable, this experiment supplies an empirical accuracy benchmark for full-participation federation. Decisions about service delivery require separate evidence on prospective case finding, participation costs and the effect of outreach on vaccination.

## Supporting information

S1 Appendix for supplementary methods

## Data Availability

The Nigeria Demographic and Health Survey recodes for 2008, 2013, 2018 and 2024 are available to registered researchers whose requests are approved by the DHS Program (https://dhsprogram.com/data/available-datasets.cfm). S1 Data contains the aggregate results used for the tables and figures. S1 Code contains the study-specific R scripts and instructions, including the script that draws the three manuscript figures from those results. The corresponding version is archived in the authors’ private GitHub repository (https://github.com/fowobajek/nigeria-zero-dose-federated-learning, commit efccb1b). Editors, reviewers and readers can obtain the same code through S1 Code.

## Data and code availability

The underlying data are available from the Demographic and Health Surveys (DHS) Program to registered researchers on approval of a project request. The analysis used the Nigeria 2008, 2013, 2018 and 2024 survey recodes available at https://dhsprogram.com/data/available-datasets.cfm. S1 Data contains the nonrestricted aggregate results, and S1 Code contains the complete study-specific analysis scripts and README. The authors also maintain the code in a private GitHub repository (https://github.com/fowobajek/nigeria-zero-dose-federated-learning). The version supplied with this article is commit d9f35f1. The supplementary code archive provides independent access for editors, reviewers and readers.

## Author contributions

Kayode Raphael Fowobaje conceived the study, developed the statistical analysis plan and analysis pipeline, performed the analysis and prepared the manuscript. Alfred Ayo Ayenigba and Gboyega Ajibola contributed to data harmonisation, interpretation of results and critical revision of the manuscript.

## Supporting information captions

S1 Data. Aggregate numerical results and diagnostic outputs. CSV files retain the precision of the original exports, including confidence limits and p-values. The accompanying index identifies the populations, comparisons and historical diagnostics.

S1 Code. Vaccination study analysis scripts and README. The archive contains the four-round input specification, model training, survey-weighted evaluation, resampling and figure code.

S1 Appendix. Supplementary methods, results and reporting index. The appendix documents sample selection, geographic coverage, secondary performance measures, the two distinct refit estimators, and the location of the complete numerical results.

## References

1. Aheto JMK, Pannell O, Dotse-Gborgbortsi W, Trimner MK, Tatem AJ, Rhoda DA, et al. Multilevel analysis of predictors of multiple indicators of childhood vaccination in Nigeria. PLoS One. 2022;17:e0269066. doi:10.1371/journal.pone.0269066.

2. Sato R. Zero-Dose, Under-Immunized, and Dropout Children in Nigeria: The Trend and Its Contributing Factors over Time. Vaccines (Basel). 2023;11:181. doi:10.3390/vaccines11010181.

3. Williams SV, Akande T, Abbas K. Systematic review of social determinants of childhood immunisation in low- and middle-income countries and equity impact analysis of childhood vaccination coverage in Nigeria. PLoS One. 2024;19:e0297326. doi:10.1371/journal.pone.0297326.

4. Dayan I, Roth HR, Zhong A, Harouni A, Gentili A, Abidin AZ, et al. Federated learning for predicting clinical outcomes in patients with COVID-19. Nat Med. 2021;27:1735–1743. doi:10.1038/s41591-021-01506-3.

5. Federal Ministry of Health and Social Welfare, National Population Commission, ICF. Nigeria Demographic and Health Survey 2024. 2025. https://www.health.gov.ng/wp-content/uploads/2025/10/NDHS-2024-Final-Report_Disseminated17102025.pdf

6. McMahan B, Moore E, Ramage D, Hampson S, Agüera y Arcas B. Communication-efficient learning of deep networks from decentralized data. Proc Mach Learn Res. 2017;54:1273–1282. https://proceedings.mlr.press/v54/mcmahan17a.html

7. Li T, Sahu AK, Zaheer M, Sanjabi M, Talwalkar A, Smith V. Federated optimization in heterogeneous networks. Proc Mach Learn Syst. 2020;2:429–450. https://proceedings.mlsys.org/paper_files/paper/2020/hash/1f5fe83998a09396ebe6477d9475ba0c-Abstract.html

8. Karimireddy SP, Kale S, Mohri M, Reddi S, Stich S, Suresh AT. SCAFFOLD: stochastic controlled averaging for federated learning. Proc Mach Learn Res. 2020;119:5132–5143. https://proceedings.mlr.press/v119/karimireddy20a.html

9. Rao JNK, Wu CFJ. Resampling inference with complex survey data. J Am Stat Assoc. 1988;83:231–241. doi:10.1080/01621459.1988.10478591.

10. National Population Commission, ICF Macro. Nigeria Demographic and Health Survey 2008. Abuja: National Population Commission and ICF Macro; 2009. Appendix B. https://dhsprogram.com/pubs/pdf/fr222/fr222.pdf

11. Jean Baptiste AE, Wagai J, Hahné S, Adeniran A, Koko RI, de Vos S, et al. High-resolution geospatial mapping of zero-dose and underimmunized children following Nigeria’s 2021 Multiple Indicator Cluster Survey/National Immunization Coverage Survey. J Infect Dis. 2024;230:e131– e138. doi:10.1093/infdis/jiad476.

