## Supplementary material for "Simulated state-based federated learning for predicting zero-dose vaccination status in Nigeria: a temporal validation study": S1 Appendix for supplementary methods

### Selection of the analytic sample

All living children aged 12–23 months with a positive sampling weight were considered. Removing the 107 children with unclassifiable first-dose status yielded the 21,745 records used to compare models. The 2024 round contributed test data only. Counts in the table are unweighted.

| Survey | Age and weight eligible | Unknown status | Included | Zero-dose |
| --- | --- | --- | --- | --- |
| 2008 | 5022 | 42 | 4980 | 2477 |
| 2013 | 5834 | 24 | 5810 | 2723 |
| 2018 | 6059 | 18 | 6041 | 2131 |
| 2024 | 4937 | 23 | 4914 | 1750 |

### Who contributed to each state client

Each survey contributed observations from all 36 states and the Federal Capital Territory. Differences in client size and sampling weights affected the server’s aggregation weights. Table_clients.csv reports the unweighted count, event count, weighted prevalence and effective sample size for every state and survey. The corresponding cohort flow and client-size graphics are included in S1 Data.

The candidate predictor set contained 49 fields. The complete variable-by-round table in S1 Data distinguishes missing preceding birth intervals among first births from other missing observations. Children with incomplete predictors remained eligible. Numeric replacement values, scales and categorical encodings were estimated on the applicable training records. Each model’s calibration groups were formed separately in the evaluation sample.

### Accuracy and probability calibration

The main manuscript reports discrimination, average precision and Brier scores. The table below gives log loss and the fitted calibration intercept and slope. For the joint calibration regression, the reference values are zero for the intercept and one for the slope. The observed estimates use the 2024 survey weights. Full pointwise intervals are in primary_metric_intervals.csv.

| Model | Log loss | Calibration intercept | Calibration slope |
| --- | --- | --- | --- |
| Centralised | 0.475865135697523 | -0.123690599498207 | 1.03918934488226 |
| FedProx | 0.492412549437689 | -0.149238594600633 | 1.05726038041115 |
| FedAvg | 0.487111815698113 | -0.100591040100735 | 1.08097138307608 |
| SCAFFOLD | 0.498660883725743 | -0.252658249491479 | 1.00972907290358 |
| Boosting | 0.496828164888749 | -0.110074124439722 | 1.34896513736156 |
| Ridge | 0.478232872157456 | -0.0772599837990665 | 0.99515509847623 |

### Final training and communication costs

The counts below apply to each initialisation. A centralised round was one epoch over pooled data. A federated round comprised a local epoch in each participating state followed by aggregation. The byte counts represent exchanged model parameters and exclude transport overhead and SCAFFOLD control messages. The update-matched centralised comparison retained the centralised model’s selected learning rate and penalty.

| Neural model | Epochs or rounds | Minibatch updates | Parameter bytes |
| --- | --- | --- | --- |
| Centralised | 35 | 9205 | 0 |
| FedProx | 4 | 1128 | 41300288 |
| FedAvg | 4 | 1128 | 41300288 |
| SCAFFOLD | 91 | 25662 | 939581552 |

### What each uncertainty interval measures

The primary paired interval resamples 2024 sampling units while keeping each child’s ensemble predictions fixed. Matching the number of final updates gives a second conditional comparison. The five-seed training-refit analysis repeats preprocessing and fitting after resampling historical and evaluation clusters, with the selected hyperparameters fixed. Its 2008 strata were broader than the original sampling strata. It quantifies variability under that implemented scheme.

An earlier diagnostic used one initialisation. Its interval was -0.00793399735375972 to 0.00767393217763634 across 200 successful draws. The reported ensemble averages five predictions before scoring and had a training-refit interval of 0.000347948005903694 to 0.00830794093223504. S1 Data keeps the earlier diagnostic in a separate folder because the estimators differ.

### Guide to the numerical supplement

Table_1_cohort.csv and cohort_flow.csv give denominators. Table_performance.csv and Table_primary_contrast.csv contain the main comparison. Table_gradient_budget_performance.csv and Table_gradient_budget_sensitivity.csv give the update-matched results. The ensemble refit interval and its replicate estimates are supplied together. Each model’s tuning file provides candidate settings and validation scores. Seed-specific performance and communication counts allow examination of the runs contributing to each neural ensemble.

Primary_calibration values are supplied in primary_calibration.csv. The subgroup file reports state, residence, maternal education, wealth and sex estimates with explicit support indicators. The intervals file retains the exported lower and upper limits, requested and successful draws and interval status for each metric. The resampling folder contains the original aggregate draws keyed to the target column in the intervals file. Missing cells represent unavailable or suppressed estimates. Supplementary files also document implementation scope, session configuration, sampling diagnostics and predictor availability.

### Observational study reporting index

This index locates the cross-sectional reporting items in the article and supporting materials. The surveys sampled households independently at each round. The temporal split concerns prediction in a later population and involves no longitudinal follow-up of a child.

| STROBE items | Location and application |
| --- | --- |
| 1–3. Design, rationale, objectives | Title, Abstract and Introduction identify the repeated surveys, the primary comparison and the temporal validation question. |
| 4–6. Design, setting, participants | Survey population and outcome and the selection table in this appendix give years, eligibility, exclusions and the later evaluation cohort. |
| 7–9. Variables, measurement and bias | Survey population and outcome, Predictors and training, and Discussion describe first-dose coding, predictor collection, recall and changes in provider definitions. |
| 10–12. Size, quantitative data and methods | Survey population and outcome and Evaluation and uncertainty describe the available population, transformations, weighting, missingness, subgroup criteria and survey resampling. |
| 13–15. Participants and outcomes | Table 1, the appendix selection table and the client and missingness files give sample sizes, outcome counts and incomplete covariates. |
| 16–17. Main and other analyses | Table 2, Fig 1, Training budget and geographic variation, and S1 Data report predictive accuracy, paired comparisons, uncertainty and secondary analyses. |
| 18–21. Interpretation and applicability | Discussion addresses the objectives, design limitations, simulation assumptions, geographic support and scope for use in later surveys. |
| 22. Funding | The submission’s financial disclosure records that the authors received no specific funding for this work. |
